# Validation of 15 Polygenic Scores for Ischemic Stroke Risk Prediction in Individuals of Bangladeshi and Pakistani Ancestry

**DOI:** 10.64898/2026.12.04.26369720

**Authors:** Paul Lacaze, Peter Fransquet, Sultana Monira Hussain, David A van Heel, Genes & Health Research Team, Diane Fatkin, Amy Brodtmann, Geoffrey Cloud, John J McNeil, Chenglong Yu

## Abstract

**Background:** Polygenic scores (PGSs) have demonstrated predictive utility for ischemic stroke (IS) beyond conventional risk factors in individuals of European ancestry. However, predictive performance across diverse ancestries remains in question. Individuals of South Asian ancestry have elevated IS risk yet remain underrepresented in research. We sought to independently validate published IS PGSs and assess their predictive performance beyond conventional risk factors specifically in individuals of Bangladeshi and Pakistani ancestry.

**Methods:** We conducted a longitudinal cohort study of 20,776 participants aged 25 to 84 years from the UK Genes & Health study, a community-based cohort with linked genomic and electronic health record data. Participants with prevalent stroke, second-degree or closer relatedness, or missing covariate data were excluded. Fifteen published IS PGSs were evaluated individually, using changes in Harrell’s C-index after adding each to a conventional risk factor model incorporating age, sex, 20 genetic principal components, systolic blood pressure, body mass index, smoking, alcohol consumption, non–high-density lipoprotein cholesterol, estimated glomerular filtration rate, and hemoglobin A1c.

**Results:** Among 20,776 participants of Bangladeshi and Pakistani ancestry (mean age, 44.1 years; 53.5% female), 308 (1.5%) experienced incident IS during a median follow-up of 8.0 years (interquartile range, 6.3–8.8). The strongest-performing PGS was associated with incident IS (adjusted hazard ratio per SD of 1.27 [95% CI, 1.13–1.42]). The conventional risk factor model achieved a C-index of 0.760. None of the 15 PGSs significantly improved discrimination when added individually to the model (ΔC-index, −0.001 to 0.004; all P≥0.21).

**Conclusions:** In this independent validation study of individuals of Bangladeshi and Pakistani ancestry, no published IS PGSs significantly improved risk discrimination beyond conventional IS risk factors. These findings underscore the importance of developing ancestry-diverse PGSs, with external validation in different target populations, before implementation.

## Introduction

Ischemic stroke (IS) is a leading cause of death and disability worldwide, making accurate targeting of interventions a major public health priority [1]. Individuals of South Asian ancestry experience a disproportionate burden of ischemic stroke [2] yet remain underrepresented in genomic and epidemiological research [3]. Individuals of Bangladeshi and Pakistani ancestry have elevated stroke risk [4] and comprise approximately 450 million people worldwide, including those living in Bangladesh, Pakistan, and their global diasporas [5]. Improving stroke risk prediction in these ancestry groups therefore has substantial implications for global stroke prevention and management. As genomic information becomes increasingly available for clinical risk assessment, it is important to establish whether emerging genetic risk prediction tools, including polygenic scores, may provide meaningful benefits in populations that have historically been underrepresented in the research underpinning their development.

Polygenic scores (PGSs) aggregate the effects of many different common genetic variants associated with disease and have emerged as promising tools for identifying individuals at increased risk of IS. Large genome-wide association studies (GWASs) have enabled the development of increasingly sophisticated IS PGSs [6–11], although most have been derived from populations of predominantly European ancestry. The performance of these scores has also been assessed in validation cohorts with predominantly European-ancestry [12–14]. Performance assessment of PGSs for IS in non-European ancestry cohorts, by contrast, has been lacking. The GIGASTROKE consortium demonstrated that PGSs were associated with IS across multiple ancestry groups, highlighting the potential of multi-ancestry genetic risk prediction. However, improvements in discrimination were modest, and the principal prediction analyses did not evaluate incremental performance beyond a comprehensive model of conventional IS risk factors [11]. Thus, despite these advances, the clinical utility of existing IS PGSs remains uncertain, particularly in underrepresented ancestry populations, because genetic associations alone do not necessarily translate into meaningful improvements in risk prediction beyond routinely available clinical risk factors.

Whether existing IS PGSs provide incremental predictive value over conventional risk factors in non-European ancestry populations remains uncertain. Independent external validation in intended target populations is therefore essential before considering clinical implementation. Although recent multi-ancestry approaches may improve prediction [15], the current evidence gap among individuals of Bangladeshi and Pakistani ancestry raises important questions about the readiness of existing scores for clinical implementation and the potential for genomic risk prediction to perpetuate, rather than reduce, disparities.

In this study, we undertook an independent validation of 15 published IS PGSs in more than 20,000 individuals of Bangladeshi and Pakistani ancestry participating in the UK Genes & Health (G&H) study, a community-based cohort with genomic data linked to longitudinal electronic health records [3, 16, 17]. We examined associations between individual scores and incident IS events, compared their discriminative performance, and assessed whether adding each score improved risk discrimination beyond conventional clinical risk factors.

## Methods

### Study population

The UK G&H study is an ongoing, community-based longitudinal study of individuals with Bangladeshi and Pakistani ancestry living in the United Kingdom (UK). Since 2015, the study has recruited volunteers aged ≥16 years who self-identify as British Bangladeshi or British Pakistani. At recruitment, participants complete a brief questionnaire collecting basic demographic information, current health status and information on parental relatedness. Participants also provide a saliva sample for DNA extraction and genetic analyses and give informed consent for lifelong linkage to their electronic health records. Linked data include local National Health Service (NHS) primary and secondary care records, as well as national datasets containing hospital admissions, cancer registrations and mortality records. The study design and recruitment procedures have been described previously [17]. The G&H study was approved by the London South East NRES Committee of the Health Research Authority (14/LO/1240). All participants provided informed consent for genetic analyses and linkage to their electronic health records.

The present genetic study was approved by the G&H data access committee (Application Reference Number S00179) and used imputed genotype data from 51,176 participants, of whom 46,417 had available phenotype data curated by the G&H team from linked electronic health records using International Classification of Diseases, Tenth Revision (ICD-10), Systematized Nomenclature of Medicine Clinical Terms (SNOMED CT), and OPCS Classification of Interventions and Procedures version 4 (OPCS-4) code lists (version010_2025_04). The analysis was restricted to participants aged 25–84 years at recruitment and exclusion of second-degree or closer relatives yielded 31,083 participants. We then excluded 282 participants with prevalent IS, defined as a first recorded diagnosis before recruitment age, and 10,025 participants with missing data for any required covariate. The final analytic cohort included 20,776 participants (**Figure 1**).

**Figure 1.**
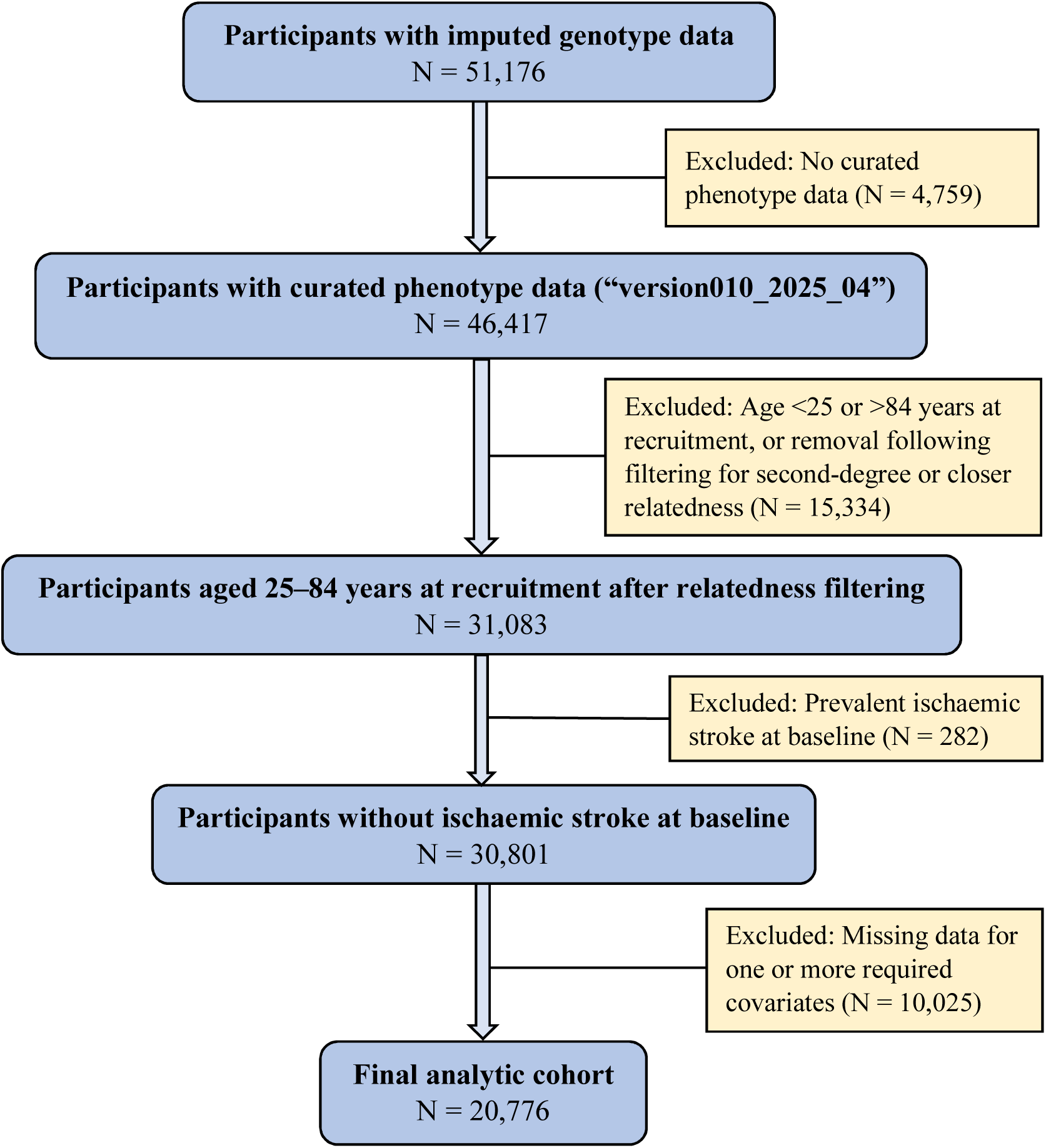
Participant selection from the Genes & Health cohort.

### Genotyping and polygenic scores

Genomic DNA was extracted from saliva samples collected at recruitment. Participants were genotyped using the Illumina Infinium Global Screening Array version 3 with additional multi-disease content. Genotype data were imputed to the Trans-Omics for Precision Medicine (TOPMed) r3 reference panel using genome build GRCh38. The present study used the January 2024 release of the imputed dataset, comprising 51,176 participants and 37,712,042 variants following post-imputation processing. Further details of genotyping, sample quality control and imputation have been described previously [18].

We downloaded all 15 PGSs for IS [8–11, 19–23] available in the PGS Catalog [24] as of 30 October 2026. Score names, source publications, PGS Catalog identifiers, and the numbers of variants reported in the Catalog and used in this study are provided in **Table S1**. Review of the source publications and Catalog records identified no reported use of G&H data in the discovery GWASs, score training or optimisation, supporting the independence of our validation cohort from the reported development datasets. Each PGS was calculated using PLINK 2 [25] as the sum of effect-allele dosages weighted by their published effect sizes. Scores were standardised to a mean of zero and a standard deviation (SD) of one within the final analytic cohort, with effect estimates reported per SD increase.

### Outcome ascertainment and follow-up

IS events were ascertained from linked electronic health records using the G&H-curated phenotype “GNH0006_IschaemicStroke” (version010_2025_04), which includes ICD-10 and SNOMED CT codes for cerebral infarction and stroke not specified as haemorrhage or infarction (**Table S2**). Participants whose first qualifying diagnosis occurred at or before recruitment were classified as having prevalent IS and excluded for the study. Incident IS was defined as the first qualifying diagnosis recorded after recruitment among participants without prevalent IS.

Time since recruitment, expressed in years, was used as the analysis time scale for the incident stroke analysis. Participants were followed from recruitment until the first recorded IS diagnosis, a recorded death or March 2025, whichever occurred first. March 2025 was assumed to be the administrative end of follow-up based on the timing of phenotype curation. The latest recorded death occurred in November 2023. Age at the end of follow-up and age at death were calculated using the month and year of birth recorded in the Stage 1 questionnaire. Where only the year of death was available, we assigned December as the month of death, except for deaths in 2023, for which we assigned November because the available death records extended only to November 2023.

### Covariates

Basic covariates included age at recruitment, sex and the first 20 genetic principal components (PCs) to account for population structure. Additional clinical covariates for IS were obtained from longitudinal electronic health records and included systolic blood pressure (SBP), body mass index (BMI), alcohol intake (units/week), non-HDL cholesterol, estimated glomerular filtration rate (eGFR), glycated haemoglobin (HbA1c) and smoking status. For each quantitative clinical variable, values outside predefined trait-specific limits were excluded, and when multiple measures of the same variable were available, the measurement closest to age at recruitment was selected, restricting measurements to those recorded before the first IS diagnosis for participants who developed IS. Smoking status was classified as current smoker or current non-smoker, with former smokers included in the latter category, using the SNOMED CT-coded record closest to age at recruitment (**Table S3**). Other potential covariates, including urine albumin-to-creatinine ratio, waist circumference and fasting and non-fasting glucose, were excluded because of extensive missingness. All analyses used the same complete-case sample of 20,776 participants to ensure comparability across PGSs and models. **Statistical Analyses**

Associations between each PGS and incident IS were assessed using Cox proportional hazards models, with hazard ratios (HRs) and 95% confidence intervals (CIs) reported per SD increase in PGS. Three models were fitted: Model 0 included the PGS alone; Model 1 additionally adjusted for age at recruitment, sex and the first 20 genetic PCs (basic covariates); and Model 2 further adjusted for SBP, BMI, alcohol intake, non-HDL cholesterol, eGFR, HbA1c and smoking status (all covariates). For PGS associations in Model 2, statistical significance was assessed using a Bonferroni-corrected threshold of P <0.0033 (0.05/15) to account for testing 15 PGSs. Reported P values were not adjusted for multiple testing.

Discrimination was assessed using Harrell’s C-index for five model specifications: PGS alone, basic covariates alone, all covariates alone, basic covariates plus PGS, and all covariates plus PGS. Incremental discrimination was quantified as the difference in C-index (ΔC-index) between corresponding models with and without the PGS. Standard errors for ΔC-index were estimated using the infinitesimal jackknife method, accounting for correlation between paired C-indices. Two-sided Wald tests were used to test whether ΔC-index differed from zero. Analyses were performed in R version 4.4.1 within the G&H Trusted Research Environment.

## Results

### Baseline characteristics and PGSs

The analytic cohort included 20,776 participants (**Figure 1**), with a mean (SD) baseline age of 44.1 (11.5) years; 53.5% were women. Current smoking was reported in 11.1% of participants at baseline, whereas recorded alcohol intake was greater than zero in only 1.1%. Mean baseline BMI was 27.6 kg/m², and mean SBP was 122.9 mmHg. Mean baseline non-HDL cholesterol, eGFR and HbA1c were 3.5 mmol/L, 85.8 mL/min/1.73 m² and 43.7 mmol/mol, respectively. Full baseline characteristics are presented in **Table 1**.

**Table 1.** Baseline characteristics of the analytic cohort.

| Characteristic | Overall |
|---|---|
| No. of participants | 20,776 |
| Age, years | 44.1 (11.5) |
| Female sex, n (%) | 11,115 (53.5%) |
| Current smoking, n (%) | 2,302 (11.1%) |
| Alcohol intake >0 units/week, n (%) | 238 (1.1%) |
| Body mass index, kg/m<sup>2</sup> | 27.6 (4.7) |
| Systolic blood pressure, mmHg | 122.9 (15.1) |
| Non-HDL cholesterol, mmol/L | 3.5 (1.1) |
| Estimated glomerular filtration rate, mL/min/1.73 m<sup>2</sup> | 85.8 (16.2) |
| Glycated haemoglobin, mmol/mol | 43.7 (13.8) |

Note: Data are presented as mean (SD) or n (%). HDL, high-density lipoprotein; SD, standard deviation.

The number of genetic variants used to calculate each IS PGS ranged from 28 to 7,036,151 (**Table S1**). Most standardised PGSs showed approximately normal distributions (**Figure 2**). Modest departures from normality were observed for scores containing fewer variants, particularly PGS000665 and PGS004597, and for some scores developed for other ancestry groups, including PGS002725 and PGS019948.

**Figure 2.**
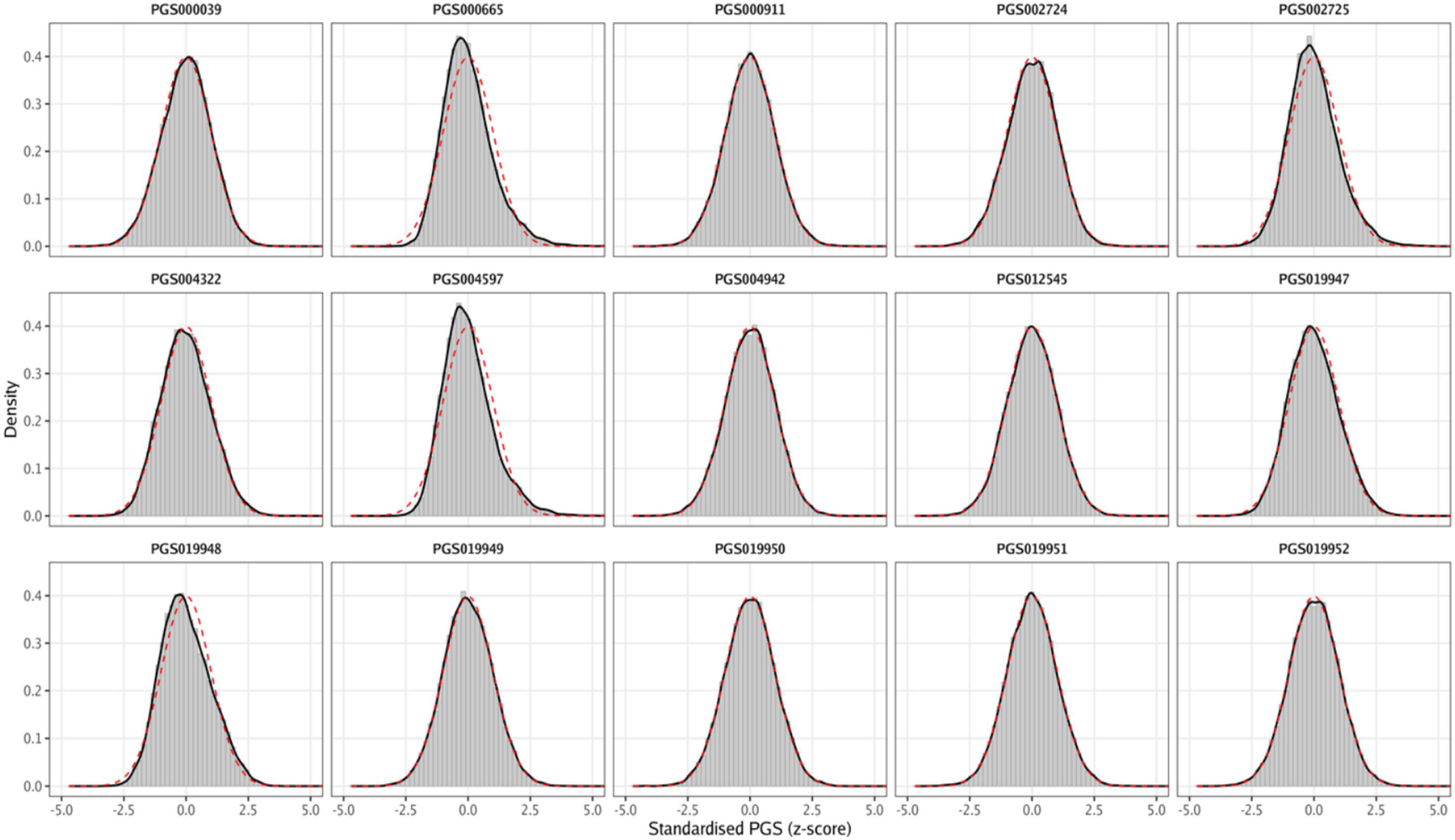
Distribution of standardized IS PGSs in the analysis sample. Histograms show the distributions of the 15 standardised PGSs in the final cohort (N = 20,776). Solid black lines indicate kernel density estimates and dashed red lines indicate the standard normal distribution.

### Associations between incident IS and PGSs

During a median follow-up of 8.0 years (IQR, 6.3–8.8), 308 (1.5%) participants experienced incident IS. In unadjusted analyses, PGS002725 (HR per SD, 1.13; 95% CI, 1.01–1.26; P=0.03) and PGS004942 (HR, 1.14; 95% CI, 1.02–1.27; P=0.02) showed nominal associations with incident IS. PGS019952 showed the strongest association (HR, 1.21; 95% CI, 1.08–1.35; P=8.08×10^−4^), meeting the Bonferroni-corrected significance threshold (**Table 2**; **Figure S1**).

**Table 2.** Associations between polygenic scores and incident ischaemic stroke.

| PGS Catalog ID | Model 0 |  | Model 1 |  | Model 2 |  |
|  | HR (95% CI) | P value | HR (95% CI) | P value | HR (95% CI) | P value |
|---|---|---|---|---|---|---|
| PGS000039 | 0.93 (0.83–1.04) | 0.20 | 0.98 (0.87–1.10) | 0.72 | 0.96 (0.85–1.08) | 0.48 |
| PGS000665 | 1.09 (0.98–1.21) | 0.12 | 1.10 (0.99–1.23) | 0.08 | 1.11 (0.99–1.24) | 0.07 |
| PGS000911 | 0.99 (0.89–1.11) | 0.87 | 0.99 (0.88–1.10) | 0.80 | 0.98 (0.87–1.10) | 0.72 |
| PGS002724 | 1.08 (0.97–1.21) | 0.17 | 1.20 (1.06–1.36) | 4.78 × 10<sup>−3</sup> | 1.11 (0.98–1.26) | 0.10 |
| PGS002725 | 1.13 (1.01–1.26) | 0.03 | 1.14 (1.03–1.27) | 0.02 | 1.12 (1.01–1.25) | 0.04 |
| PGS004322 | 1.04 (0.93–1.16) | 0.50 | 1.04 (0.93–1.17) | 0.47 | 1.04 (0.93–1.17) | 0.47 |
| PGS004597 | 1.06 (0.95–1.19) | 0.28 | 1.07 (0.96–1.19) | 0.23 | 1.07 (0.96–1.20) | 0.21 |
| PGS004942 | 1.14 (1.02–1.27) | 0.02 | 1.24 (1.10–1.40) | 4.33 × 10<sup>−4</sup> | 1.16 (1.03–1.31) | 0.02 |
| PGS012545 | 1.04 (0.93–1.16) | 0.49 | 1.10 (0.98–1.23) | 0.11 | 1.06 (0.95–1.19) | 0.29 |
| PGS019947 | 1.07 (0.95–1.19) | 0.25 | 1.01 (0.89–1.16) | 0.84 | 1.01 (0.88–1.16) | 0.87 |
| PGS019948 | 1.12 (1.00–1.25) | 0.05 | 1.09 (0.94–1.27) | 0.25 | 1.10 (0.95–1.28) | 0.20 |
| PGS019949 | 1.10 (0.98–1.22) | 0.11 | 1.06 (0.94–1.19) | 0.36 | 1.06 (0.95–1.19) | 0.30 |
| PGS019950 | 1.11 (0.99–1.24) | 0.07 | 1.17 (1.04–1.32) | 0.01 | 1.16 (1.03–1.31) | 0.01 |
| PGS019951 | 1.07 (0.96–1.20) | 0.21 | 1.10 (0.98–1.23) | 0.09 | 1.10 (0.98–1.23) | 0.11 |
| PGS019952 | 1.21 (1.08–1.35) | 8.08 × 10<sup>−4</sup> | 1.28 (1.14–1.44) | 2.33 × 10<sup>−5</sup> | 1.27 (1.13–1.42) | 5.64 × 10<sup>−5</sup> |

Notes: HRs and 95% CIs are reported per standard deviation increase in each PGS. Model 0: PGS alone. Model 1: adjusted for age at recruitment, sex and the first 20 genetic PCs. Model 2: additionally adjusted for smoking status, alcohol intake, BMI, SBP, non-HDL cholesterol, eGFR, and HbA1c at baseline. CI, confidence interval; HDL, high-density lipoprotein; HR, hazard ratio; PGS, polygenic score.

After adjustment for age, sex and the first 20 genetic PCs, and further adjustment for clinical covariates, PGS002725 and PGS004942 remained nominally associated with incident IS (P<0.05). PGS019952 consistently showed the strongest association, with an HR of 1.27 per SD increase in the fully adjusted model (95% CI, 1.13–1.42; P=5.64×10^−5^), remaining significant after correction for multiple testing.

### Discrimination and incremental predictive value

C-indices for PGS-only models ranged from 0.503 to 0.558 (**Figure 3**; **Table S4**). PGS019952 had the highest C-index when assessed as a standalone variable (0.558; 95% CI, 0.527–0.589) and was the only score with a 95% CI entirely above 0.5.

**Figure 3.**
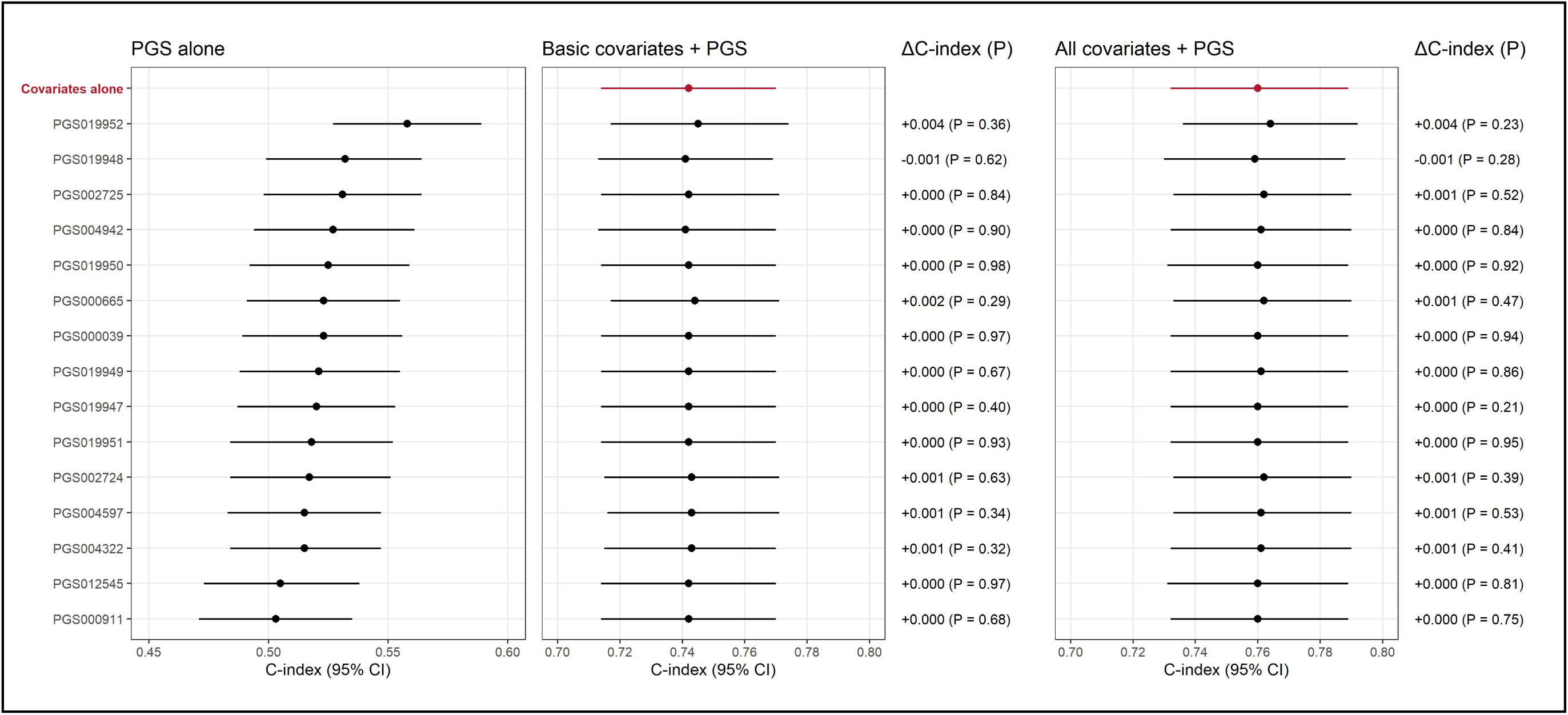
Discrimination and incremental predictive value of polygenic scores for incident ischaemic stroke.

The C-index of the model comprising conventional IS risk factors was 0.742 (95% CI, 0.714–0.770) for basic covariates and 0.760 (95% CI, 0.732–0.789) for all covariates. Adding a PGS to the basic covariate model yielded C-indices ranging from 0.741 to 0.745. Changes in C-indices (ΔC-indices) after adding the PGSs ranged from −0.001 to 0.004. None of these changes in C-indices were statistically significant, with regards to improvement in discrimination beyond basic covariates. PGS019952 yielded the largest increase (ΔC-index, 0.004; P=0.36) but this increase was still not statistically significant.

Adding each PGS individually to the fully adjusted model yielded C-indices ranging from 0.759–0.764. The ΔC-indices ranged from −0.001 to 0.004, none of which resulted in a statistically significant improvement in discrimination beyond the full set of covariates. The largest increase was again observed for PGS019952 (ΔC-index, 0.004; P=0.23).

## Discussion

In this prospective study of 20,776 individuals of Bangladeshi and Pakistani ancestry living in the UK, we evaluated 15 contemporary PGSs for IS. Over a median follow-up of 8.0 years, during which 308 incident IS events occurred, none of the 15 PGSs significantly improved discrimination beyond conventional IS risk factors. Although some published IS PGSs have demonstrated predictive utility in predominantly European-ancestry populations, we found no statistically significant incremental improvement in discrimination in this cohort after accounting for conventional risk factors. These findings raise concerns about the clinical applicability of existing IS PGSs, derived primarily from European ancestry populations, across non-European ancestry groups. They also highlight the importance of considering differences in stroke mechanisms and conventional vascular risk factor profiles when evaluating genetic risk prediction across populations. Our study findings highlight the need for more inclusive, multi-ancestry approaches to PGS development and validation before implementation.

Our findings reinforce the need to develop PGSs from more diverse discovery populations. This challenge stems from many years of discovery GWAS comprising predominantly individuals of European ancestry. Although some recent GWAS efforts have been more inclusive of other ancestries [26, 27], including for IS [11], more work is needed in this area. PGSs developed predominantly in European-ancestry populations have demonstrated variable transferability to other ancestry groups. Previous studies using the G&H cohort have shown variable transferability of PGSs for cardiometabolic traits, including coronary artery disease and type 2 diabetes [3, 16]. In our study of IS, a European-derived IS PGS (PGS019952) showed the strongest association with IS events in the G&H cohort. Scores developed using East Asian or African ancestry data did not demonstrate superior predictive performance in this population. None of the 15 published IS PGSs evaluated were developed in discovery populations predominantly comprising individuals of Bangladeshi or Pakistani ancestry. Whether PGSs need to be developed specifically and separately in every major ancestry group for IS remains an open question. Discovery sample size, linkage disequilibrium, allele frequencies, score construction and phenotype ascertainment may also influence performance, although our comparison could not distinguish their individual contributions. These findings emphasize the importance of evaluating individual scores directly in their intended target populations rather than assuming that their performance can be predicted from discovery ancestry alone.

Our findings also reinforce the need to validate and assess the performance of PGSs in more diverse validation cohorts. Notably, the strongest-performing PGS remained significantly associated with incident IS after adjustment for conventional risk factors, yet its addition produced only a small, statistically nonsignificant improvement in discrimination. This distinction between genetic association and incremental predictive performance is important when evaluating the potential clinical utility of PGSs. Validation of a new PGS in a predominantly European validation cohort is not sufficient to support implementation or clinical use, and independent validation studies in other ancestries are critical to inform possible implementation. The limited availability of large, well-phenotyped longitudinal genomic cohorts representing non-European ancestry populations remains a major barrier to such evaluations. The G&H cohort provides an important resource for addressing this evidence gap.

An additional consideration when interpreting these findings is the differing burden and distribution of ischemic stroke risk factors across ancestry populations. Previous UK studies have reported higher stroke incidence among individuals of Pakistani ancestry than among White British individuals, alongside differences in vascular risk factor profiles, including a substantial burden of diabetes and adiposity and potentially different patterns of hypertension, atrial fibrillation, and alcohol consumption. Differences in the underlying mechanisms of IS may also be relevant. In particular, cerebral small vessel disease is strongly associated with hypertension and diabetes, and its contribution to IS may differ across ancestry populations. Because the genetic architecture and relative contributions of conventional risk factors may vary between small vessel, large artery, and cardioembolic stroke, PGSs developed for IS as a composite outcome may not capture susceptibility equally across these etiologically distinct subtypes. Furthermore, genetic susceptibility to upstream vascular conditions, including diabetes, hypertension, atrial fibrillation, and atrial cardiomyopathy, may provide complementary predictive information that is not fully captured by PGSs developed specifically for IS. Whether such trait-specific or combined genetic scores improve prediction in Bangladeshi and Pakistani ancestry populations warrants investigation.

The limited improvement in discrimination observed in our study may therefore reflect several overlapping mechanisms, including differences in the transferability of genetic predictors, the distribution of IS subtypes, and the relative contributions of genetic susceptibility and conventional vascular risk factors. Importantly, these explanations are not mutually exclusive, and our findings do not establish that environmental or lifestyle factors outweigh genetic susceptibility in this population. The mean HbA1c in our cohort was 43.7 mmol/mol, suggesting a substantial burden of dysglycemia, although this population mean does not establish the prevalence of diabetes or the adequacy of glycemic control. Similarly, the relative importance of hypertension, diabetes, and other vascular risk factors for IS could not be compared directly with European-ancestry populations because our study did not include a comparator cohort.

Furthermore, the risk factor profiles and stroke incidence of Bangladeshi and Pakistani individuals living in the UK may not be directly representative of populations living in Bangladesh and Pakistan, given differences in environmental exposures, socioeconomic circumstances, and access to health care. Migration-related differences in diet, physical activity, metabolic health, and vascular risk factor management could influence both the distribution of stroke mechanisms and the apparent contribution of inherited susceptibility to IS risk. However, whether genetic predictors would have greater or lesser incremental value in populations living in Bangladesh and Pakistan cannot be inferred from our findings. Our study did not include a European-ancestry comparator group or populations residing in Bangladesh or Pakistan and therefore could not distinguish these potential explanations. Further studies incorporating direct ancestry-group comparisons and validation in countries of origin are needed to establish the generalizability and clinical utility of IS PGSs across these populations.

Strengths of this study include the comprehensive evaluation of all 15 published IS PGSs available in the PGS Catalog, combined with a high-quality longitudinal study with IS outcome ascertainment in a historically underrepresented ancestry group. Such longitudinal genetic epidemiological analyses have previously been limited by the scarcity of sufficiently large datasets representing these ancestry populations. Applying published weights without optimization in G&H allowed evaluation of the scores as externally developed predictors. The use of the same participants across all scores and models supported direct comparisons, while adjustment for routinely recorded clinical factors addressed whether PGSs added information beyond measures relevant to clinical assessment.

There are several limitations of our study. First, the analysis excluded a substantial proportion of otherwise eligible participants because of relatedness and missing covariate data. Approximately 30% of participants were excluded during the combined age and relatedness filtering step, although the separate contribution of relatedness was not quantified. The exclusions may have introduced selection bias. Moreover, G&H is a volunteer cohort recruited through community and health care settings and may not be representative of all individuals of Bangladeshi and Pakistani ancestry. Second, IS outcomes were identified from electronic health records using a curated phenotype that includes unspecified stroke, and IS subtypes were not distinguished. Misclassification and differences in IS subtype composition may therefore have affected PGS performance. The absence of subtype-specific outcome data also prevented us from evaluating whether PGS performance differed between small vessel, large artery, and cardioembolic stroke. Third, clinical measurements in the G&H cohort, used as covariates in the model, were selected according to proximity to recruitment and were not uniformly obtained at baseline. Some were recorded after recruitment, although quantitative measurements for participants who developed IS were restricted to those preceding diagnosis. This approach may have introduced temporal misalignment between the prediction baseline and clinical risk factor ascertainment. Our analyses also focused on discrimination rather than calibration, risk reclassification, or clinical net benefit. Finally, follow-up relied on an assumed administrative end date and death records available only through November 2023, with month imputation where necessary, introducing uncertainty in censoring times. Despite these limitations, the study provides independent external validation of published IS PGSs in a large cohort of individuals of Bangladeshi and Pakistani ancestry.

In conclusion, none of the 15 published IS PGSs significantly improved risk discrimination beyond conventional clinical risk factors in this longitudinal cohort of individuals of Bangladeshi and Pakistani ancestry. Despite the association of some scores with incident IS, these findings do not support their addition to conventional risk prediction models in this population based on discrimination alone. The results also underscore the importance of understanding population differences in vascular risk factor profiles and stroke mechanisms when interpreting PGS performance. Given the substantial global population represented by these ancestry groups, the findings raise important concerns about the clinical applicability of existing IS PGSs and reinforce the need for more inclusive, multi-ancestry approaches to PGS development and external validation before clinical implementation.

## Data Availability

Access to data from the Genes & Health study can be made upon application.

https://www.genesandhealth.org/researchers/apply-for-access/

## Acknowledgements

We thank Social Action for Health, Centre of The Cell, members of our Community Advisory Group, and staff who have recruited and collected data from volunteers. We thank the NIHR National Biosample Centre (UK Biocentre), the Social Genetic & Developmental Psychiatry Centre (King’s College London), Wellcome Sanger Institute, and Broad Institute for sample processing, genotyping, sequencing and variant annotation. This work uses data provided by patients and collected by the NHS as part of their care and support. This research utilised Queen Mary University of London’s Apocrita HPC facility, supported by QMUL Research-IT, http://doi.org/10.5281/zenodo.438045

We thank: Barts Health NHS Trust, NHS Clinical Commissioning Groups (City and Hackney, Waltham Forest, Tower Hamlets, Newham, Redbridge, Havering, Barking and Dagenham), East London NHS Foundation Trust, Bradford Teaching Hospitals NHS Foundation Trust, Public Health England (especially David Wyllie), Discovery Data Service/Endeavour Health Charitable Trust (especially David Stables), Voror Health Technologies Ltd (especially Sophie Don), NHS England (for what was NHS Digital) -for GDPR-compliant data sharing backed by individual written informed consent.

Most of all we thank all of the volunteers participating in Genes & Health.

A favourable ethical opinion for the main Genes & Health research study was granted by NRES Committee London - South East (reference 14/LO/1240) on 16 Sept 2014. Queen Mary University of London is the Sponsor, and Data Controller.

## Funding

Genes & Health is/has recently been core-funded by Wellcome (WT102627, WT210561), the Medical Research Council (UK) (M009017, MR/X009777/1, MR/X009920/1), Higher Education Funding Council for England Catalyst, Barts Charity (845/1796), Health Data Research UK (for London substantive site), and research delivery support from the NHS National Institute for Health Research Clinical Research Network (North Thames). We acknowledge the support of the National Institute for Health and Care Research Barts Biomedical Research Centre (NIHR203330); a delivery partnership of Barts Health NHS Trust, Queen Mary University of London, St George’s University Hospitals NHS Foundation Trust and St George’s University of London

Genes & Health is/has recently been funded by Alnylam Pharmaceuticals, Genomics PLC; and a Life Sciences Industry Consortium of AstraZeneca PLC, Bristol-Myers Squibb Company, GlaxoSmithKline Research and Development Limited, Maze Therapeutics Inc, Merck Sharp & Dohme LLC, Novo Nordisk A/S, Pfizer Inc, Takeda Development Centre Americas Inc.

Professor Lacaze is supported by a National Heart Foundation Future Leader Fellowship (107171) and National Health and Medical Research Council of Australia Investigator Grant (2026325). Doctor Yu is supported by a Vanguard Grant (grant no.: 108071-2024_VG) from the National Heart Foundation of Australia. Professor McNeil is supported by an MHRMC Leadership Fellowship (GNT 2033013).

## Disclosures

None

## Notes

### Competing Interest Statement

The authors have declared no competing interest.

### Clinical Trial

n/a

### Author Declarations

A favourable ethical opinion for the main Genes & Health research study was granted by NRES Committee London - South East (reference 14/LO/1240) on 16 Sept 2014.

